# A coronary artery disease polygenic risk score modestly improves five-year risk prediction and clinical utility at guideline thresholds in an Australian cohort

**DOI:** 10.64898/2026.12.18.26370936

**Authors:** Mathew R. Muyinda, Stuart MacGregor, Mathias Seviiri, Sonia Shah, Nirmala Pandeya, Catherine M. Olsen, David C. Whiteman, Ellie Paige

## Abstract

**Background:** Most evaluations of coronary artery disease (CAD) polygenic risk scores (PRSs) report discrimination but rarely clinical utility. We assessed whether a CAD PRS improves five-year CAD prediction and clinical utility at guideline treatment thresholds.

**Methods:** We developed sex-stratified cause-specific Cox models in 14,074 QSkin Sun and Health Study participants of European genetic ancestry, aged 45–79 years without cardiovascular disease. The clinical model included age, body mass index, area-level disadvantage, smoking, diabetes, lipid- and blood pressure-lowering medication and aspirin; the integrated model added the PRS. We assessed discrimination, calibration, accuracy and net benefit at the 5% and 10% thresholds, and described reclassification.

**Results:** Within five years, 434 developed CAD. The PRS hazard ratio per standard deviation was 1.42 (95% confidence interval [CI] 1.33–1.52). Adding the PRS increased time-dependent area under the curve from 0.737 to 0.753 (difference 0.016, 95% CI 0.007–0.026) and index of prediction accuracy from 2.25% to 2.70% (0.44 percentage points, 0.05–0.94). The PRS reclassified 11.6% of participants; 16.1% of those developing CAD moved up and 10.4% down. Net benefit increased by 5.5 per 10,000 at both thresholds, or one additional net future CAD case identified for treatment per 1,800 assessed. In exploratory subgroup analyses, net benefit increased at both thresholds only in males and at ages 60–79.

**Conclusions:** A CAD PRS modestly improved CAD prediction and clinical utility at guideline thresholds. Its value against the full guideline risk equation needs testing in clinical trials and cost-effectiveness analyses before routine use.

## 1 Introduction

Coronary artery disease (CAD), the main form of cardiovascular disease (CVD), is the leading cause of death worldwide.^1^ In Australia, it was the second-leading cause of death in 2024, accounting for 8.7% of deaths,^2^ and the largest single contributor to disease burden.^3^

Primary prevention depends on identifying people at increased risk before disease develops. Clinical prediction models estimate short-term CVD risk from conventional risk factors such as age, sex, smoking, blood pressure, cholesterol and diabetes,^4^ and guidelines use these estimates to guide treatment. The Australian guideline classifies five-year CVD risk as low (<5%), intermediate (5% to <10%) or high (≥10%). It recommends lipid- and blood pressure-lowering medicines at high risk and says to consider them at intermediate risk depending on clinical context.^5^ However, about one-third of new CVD events in high-income countries occur in people classified as low risk.^6^ This reflects both the large size of the low-risk group and unexplained risk that clinical predictors alone do not capture.

The heritability of CAD is about 34–60%,^7,8^ and genome-wide association studies (GWAS) have identified 393 associated loci.^9^ A polygenic risk score (PRS) combines many variants, each weighted by its association with disease, into a single estimate of genetic risk. Added to clinical risk models, CAD PRSs have typically increased the C-statistic by 0.01 to 0.02 (range −0.002 to 0.03), mostly in European-ancestry populations.^10^ A PRS may also identify people who would gain most from preventive treatment. In lipid-lowering trials, absolute risk reductions were about three times larger in people at high polygenic risk than in others.^10,11^

The added value of a PRS depends on the risk equation it is added to, the time horizon and the thresholds used to guide treatment decisions. Much of the evidence comes from equations that predict 10-year risk, such as SCORE2^12^ and QRISK3,^13^ and most studies report changes in the C-statistic or reclassification indices rather than clinical utility.^10^ In contrast, the Australian guideline uses a risk equation that predicts five-year risk, with thresholds of 5% and 10% to guide treatment.^5^ Two Australian studies have evaluated PRSs at this horizon. In one, adding a CAD PRS to conventional risk factors increased the area under the receiver operating characteristic curve (AUC) for five-year myocardial infarction or coronary death by 0.013 in people aged 70 years or older.^14^ In a recent pooled analysis of cohorts with a broader age range of 45–79 years, it increased the C-statistic for five-year CVD by the same amount.^15^

Neither study assessed CAD prediction across ages 45–79 years. We evaluated whether adding a CAD PRS to clinical predictors improves five-year CAD prediction, reclassification and clinical utility at the 5% and 10% thresholds in a contemporary Australian population-based cohort aged 45–79 years.

## 2 Methods

### 2.1 Data availability statement

The de-identified data we analysed are not publicly available. Data from Services Australia cannot be shared; however, other QSkin data may be shared on request to the QSkin Study principal investigator, subject to ethical and regulatory clearances from the host institution. Analysis code used to generate all results, tables and figures will be made publicly available on publication at https://github.com/mathew-rm/cad_prs_added_value_qskin, maintained by the first author. MRM had full access to all the data in the study and takes responsibility for its integrity and the data analysis.

### 2.2 Study population and time origin

The QSkin Sun and Health Study is a population-based cohort of adults recruited in Queensland, Australia, in 2010–2012.^16^ Participants completed a baseline questionnaire on demographic, anthropometric, lifestyle and medical characteristics, and consented to linkage with Queensland hospital admitted patient data collection (QHAPDC), National Death Index (NDI), Pharmaceutical Benefits Scheme (PBS) and Medicare Benefits Schedule (MBS) records. Hospital records were available from 1 November 2010. Follow-up started at a landmark six months after the later of enrolment and PBS/MBS linkage consent, and we used PBS and MBS records from those six months to ascertain medication use and diabetes. We included genotyped participants of European genetic ancestry who consented to use their genetic data for non-skin cancer research and PBS/MBS linkage, enrolled on or after 1 November 2010 and, at the landmark, were alive, aged 45–79 years and free of CVD. We excluded those who failed genetic quality control or had no CAD PRS due to computation failure. Genetic quality control assessed sample and variant quality, genetic ancestry, sex concordance and relatedness (Supplementary Methods S1–S2). The QIMR Berghofer Human Research Ethics Committee approved the study (protocols P3956, P1309 and P2034), and all participants gave written consent.

### 2.3 Outcome and predictors

The outcome was incident CAD defined as the first hospital admission with a principal diagnosis of International Statistical Classification of Diseases and Related Health Problems, Tenth Revision (ICD-10) I20–I25 or death with an underlying cause of I20–I25. Follow-up ran from the landmark to CAD, non-CAD death or 28 February 2021 (Supplementary Methods S3). We chose clinical predictors to match the Australian guideline calculator^5^ as closely as the data allowed. These were age, sex, area-level socio-economic disadvantage (Socio-Economic Indexes for Areas [SEIFA] Index of Relative Socio-economic Disadvantage [IRSD]), smoking status, diabetes, lipid-lowering and blood pressure-lowering medication, and regular aspirin use, which stood for the calculator’s antithrombotic medicines (Supplementary Methods S4). QSkin did not measure systolic blood pressure or cholesterol, so we included body mass index (BMI) as a partial proxy for cholesterol, as non-laboratory risk equations do.^17^ We selected the PRS, PGS004697,^18^ from eligible scores in the PGS Catalog^19^ as the one with the largest discovery GWAS effective sample size, without reference to its performance in QSkin. We calculated it from imputed genotypes using PLINK,^20^ retaining 99.3% of published variants, and standardised it to mean zero and standard deviation (SD) one (Supplementary Methods S2, Supplementary Table S1).

### 2.4 Statistical Analysis

#### 2.4.1 Model development

We fitted two cause-specific Cox models for CAD over all available follow-up, censoring non-CAD deaths, and predicted five-year risks from them. The clinical model included the clinical predictors, and the integrated model added the CAD PRS. Both models had sex-specific baseline hazards, interactions of sex with age, diabetes and smoking based on the literature,^21–23^ and restricted cubic splines with four knots for age and three for BMI. We used all eligible participants without a formal sample size calculation, and limited the clinical and integrated models to 18 and 19 prespecified parameters. We multiply imputed missing BMI, SEIFA IRSD, smoking and aspirin use (20 datasets) using additive regression with bootstrapping and predictive mean matching,^24^ with all predictors, outcome information and auxiliary variables in the imputation model. We assessed proportional hazards in each imputed dataset using scaled Schoenfeld residuals (Supplementary Methods S5).

#### 2.4.2 Association, risk distribution and additional information

We summarised the association of the PRS with CAD, adjusted for clinical predictors, as the hazard ratio per SD, and measured each predictor’s predictive signal by the imputation-adjusted likelihood-ratio *χ*^2^ minus its degrees of freedom (*χ*^2^ − *df*).^25^ We quantified the information added by the PRS as the fraction of new information (FNI),^26^ the share of the integrated model’s predictive information not captured by the clinical model, on two scales. On the variance scale, the FNI is one minus the ratio of the variance of clinical model risks to that of integrated model risks. On the likelihood-ratio scale, it is one minus the ratio of the clinical to the integrated model’s likelihood-ratio *χ*^2^, corrected for optimism. Zero means the PRS adds no new information. Back-to-back histograms and raincloud plots compared the distributions of clinical and integrated risks, and scatterplots compared each participant’s two risks and the risk difference by age (Supplementary Methods S6).

#### 2.4.3 Prediction performance

We assessed model performance at five years after the landmark, treating non-CAD deaths as censored, and expressed the incremental value of the PRS as integrated-minus-clinical differences. We measured discrimination, how well a model ranks people who develop CAD above those who do not, by the time-dependent AUC (0.5 is chance and 1 perfect ranking).^27^ We assessed calibration, the agreement between predicted and observed risks, by the observed-to-expected (O/E) ratio (1 is ideal, values below 1 indicate overprediction and values above 1 indicate underprediction) and the five-year calibration slope (1 is ideal, and values below 1 indicate predictions that are too extreme while values above 1 indicate predictions that are too moderate).^28^ We also plotted calibration curves estimated by locally estimated scatterplot smoothing for censored data (LOESScd)^29^ and summarised each curve by the mean (integrated calibration index [ICI]), median (E50) and 90th percentile (E90) absolute difference between each predicted risk and the optimism-corrected curve, where lower values indicate closer agreement.^30^ We measured overall accuracy, which reflects both discrimination and calibration, by the index of prediction accuracy (IPA), the proportional reduction in mean squared prediction error relative to a null model that assigns everyone the cohort-average risk. Higher IPA values indicate better accuracy, zero no improvement over the null model, and negative values worse accuracy.^31^ We measured risk separation, how widely predicted risks spread around the average, by the standardised total gain (TG; 0 is no separation and 1 complete separation)^32^ (Supplementary Methods S7).

#### 2.4.4 Reclassification

We classified five-year CAD risks as low (<5%), intermediate (5% to <10%) or high (≥10%)^5^ and described movement between clinical- and integrated-model categories. At each threshold, we compared the numbers each model placed at or above it among participants who developed CAD within five years (cases) and those CAD-free at five years (non-cases). More cases and fewer non-cases at or above a threshold are improvements. We estimated five-year CAD incidence in each movement group with the Aalen–Johansen estimator, treating non-CAD death as a competing event (Supplementary Methods S8). A treatment threshold is the risk at which the expected benefit of treatment balances its harms.^33^ Therefore, moving people above a threshold improves treatment decisions on average only if their observed incidence is above the threshold, and moving people below a threshold improves decisions on average if their incidence is below it.^34^

#### 2.4.5 Clinical utility

We assessed clinical utility by decision curve analysis at thresholds from 0% to 15%, summarised at 5% and 10%.^33^ We compared the models with each other and with treating everyone (Treat All), treating no one (Treat None) and perfect prediction, which selects all future cases and no non-cases. Net benefit is the number of future cases identified for treatment (true positives) minus the number of non-cases treated unnecessarily (false positives) weighted by the odds of the threshold, per 10,000 people. A model is useful at a threshold if its net benefit exceeds that of Treat All and Treat None. We expressed a gain in net benefit as the test tradeoff, the number of people who would need a PRS assessment to identify one additional net future case or to avoid one net unnecessary treatment^35,36^ (Supplementary Methods S9).

#### 2.4.6 Internal validation and subgroups

We corrected performance measures, net benefit and their corresponding integrated-minus-clinical differences for optimism using 1,000 bootstrap resamples in each imputed dataset,^37,38^ and obtained 95% confidence intervals (CIs) for the corrected estimates and their differences by the two-stage bootstrap.^39^ In each imputed dataset, both models were refitted in each of 1,000 further bootstrap samples and corrected for optimism there with 100 bootstrap resamples, and the 2.5th and 97.5th percentiles of the 1,000 corrected estimates gave the CI. We report net benefit without CIs, because the preferred strategy is the one with the highest expected net benefit, irrespective of sampling uncertainty.^40^ We averaged estimates and confidence limits across imputations (Supplementary Methods S10). In exploratory analyses, we evaluated the full-cohort models in females, males and participants aged 45–59 and 60–79 years (Supplementary Methods S11). We used R v4.6.2, and R v4.5.0 for internal validation on a computing cluster^41^ (Supplementary Methods S12) and followed the Transparent Reporting of a multivariable prediction model for Individual Prognosis or Diagnosis (TRIPOD) guidance^42^ (TRIPOD+AI Checklist, Supplemental Material).

## 3 Results

### 3.1 Participants and outcomes

Of 43,742 QSkin participants, we included 14,074 after excluding those not genotyped (24,623), without the required consent or enrolled before hospital linkage (1,371), outside the age range (1,326), with prior CVD (569), or failing genetic quality control or without a PRS (1,779) (**Figure 1**). Mean age at the landmark was 58.6 years (SD 7.0; range 45.0–76.1, with 95% aged 69.3 years or younger), and 55.2% were female, 4.6% had diabetes, 5.8% were current smokers, 14.7% were in the most disadvantaged SEIFA quintile, and 18.9%, 14.2% and 10.8% used lipid-lowering medication, blood pressure-lowering medication and regular aspirin, respectively (**Table 1**). During a median follow-up of 9.13 years (interquartile range 8.96–9.42), 883 participants (6.3%) developed CAD. This gave about 46 events per parameter in the integrated model. Within five years, 434 (3.1%) developed CAD and 35 died from non-CAD causes without a CAD event. Five-year cumulative incidence of CAD was 3.1% (95% CI 2.8–3.4) overall, 1.7% (1.5–2.1) in females and 4.7% (4.2–5.3) in males, and rose from 1.8% (1.3–2.3) in the lowest to 4.6% (3.9–5.5) in the highest PRS quintile (Supplementary Table S2, Supplementary Figures S1–S2).

**Figure 1.**
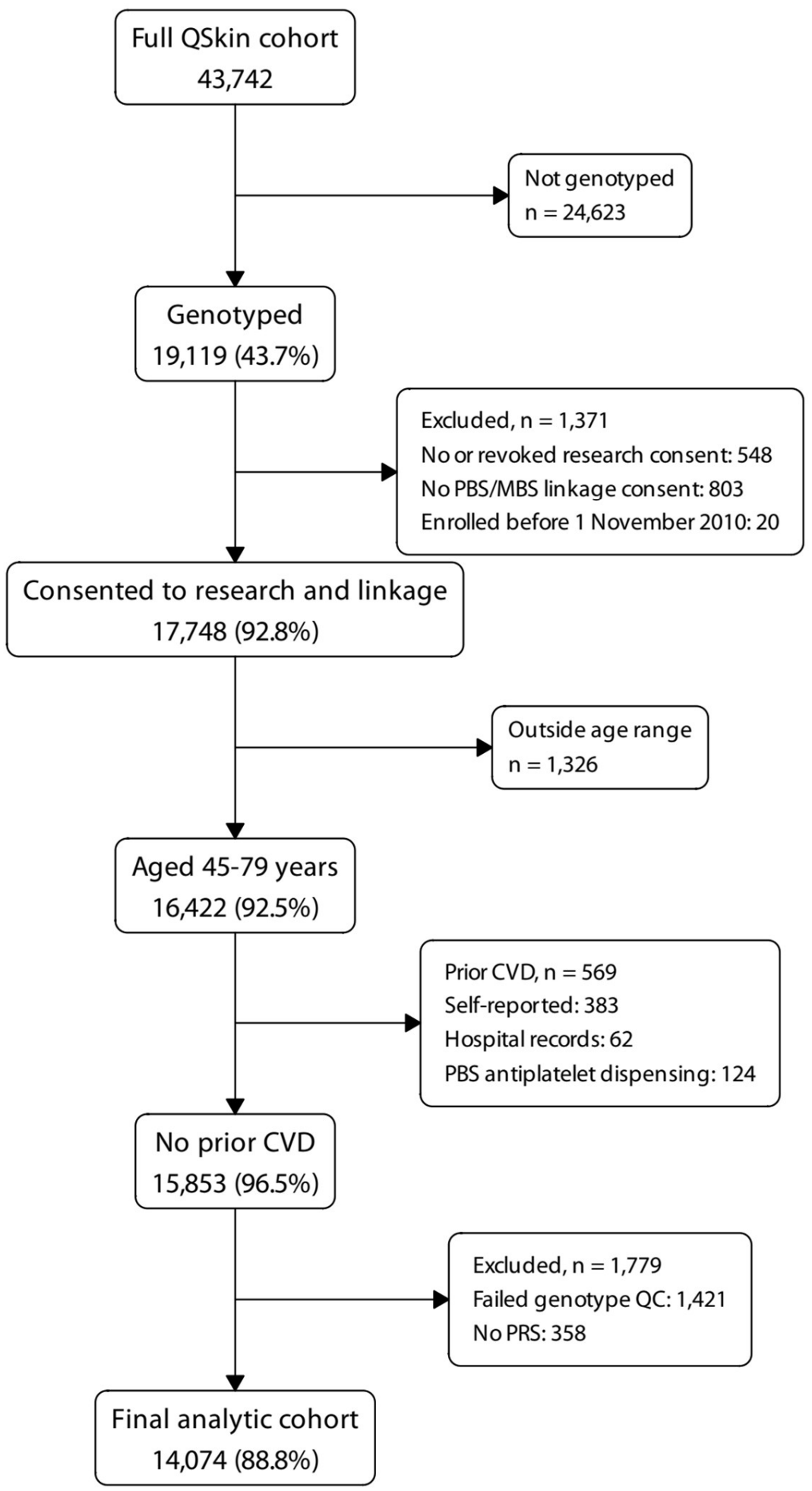
Selection of the analytic cohort. Age and prior cardiovascular disease were assessed at the landmark, six months after the later of enrolment and linkage consent. Percentages use the number entering each step as the denominator. CVD, cardiovascular disease; MBS, Medicare Benefits Schedule; PBS, Pharmaceutical Benefits Scheme; PRS, polygenic risk score; QC, quality control

**Table 1.** Baseline characteristics of the analytic cohort overall and by sex.

| **Characteristic** | **Overall**<br>N = 14,074 | **Female**<br>N = 7,772 (55.2%) | **Male**<br>N = 6,302 (44.8%) |
|---|---|---|---|
| Outcome |  |  |  |
| Incident CAD, n (%) |  |  |  |
| No CAD during follow-up | 13,191 (93.7) | 7,464 (96.0) | 5,727 (90.9) |
| CAD during follow-up | 883 (6.3) | 308 (4.0) | 575 (9.1) |
| Demographics |  |  |  |
| Age (years) |  |  |  |
| Mean (SD) | 58.6 (7.0) | 58.0 (7.0) | 59.3 (6.8) |
| Median (Q1, Q3) | 58.8 (52.8, 64.5) | 58.0 (52.1, 63.7) | 59.8 (53.8, 65.2) |
| SEIFA IRSD |  |  |  |
| Mean (SD) | 1,005.0 (57.8) | 1,005.7 (57.5) | 1,004.1 (58.2) |
| Median (Q1, Q3) | 1,016.2 (967.4, 1,043.1) | 1,016.2 (970.0, 1,043.6) | 1,014.9 (967.4, 1,042.6) |
| Missing | 17 | 8 | 9 |
| SEIFA IRSD quintile, n (%) |  |  |  |
| Q1 (most disadvantaged) | 2,063 (14.7) | 1,103 (14.2) | 960 (15.3) |
| Q2 | 2,302 (16.4) | 1,244 (16.0) | 1,058 (16.8) |
| Q3 | 2,588 (18.4) | 1,466 (18.9) | 1,122 (17.8) |
| Q4 | 4,471 (31.8) | 2,502 (32.2) | 1,969 (31.3) |
| Q5 (least disadvantaged) | 2,633 (18.7) | 1,449 (18.7) | 1,184 (18.8) |
| Missing | 17 | 8 | 9 |
| Clinical and lifestyle factors |  |  |  |
| Body mass index (kg/m<sup>2</sup>) |  |  |  |
| Mean (SD) | 27.2 (5.1) | 26.9 (5.6) | 27.7 (4.4) |
| Median (Q1, Q3) | 26.5 (23.8, 29.8) | 25.8 (22.9, 29.7) | 27.0 (24.8, 29.8) |
| Missing | 410 | 278 | 132 |
| Smoking status, n (%) |  |  |  |
| Never | 8,121 (57.8) | 4,893 (63.1) | 3,228 (51.3) |
| Past | 5,099 (36.3) | 2,455 (31.7) | 2,644 (42.1) |
| Current | 821 (5.8) | 406 (5.2) | 415 (6.6) |
| Missing | 33 | 18 | 15 |
| Diabetes, n (%) | 650 (4.6) | 265 (3.4) | 385 (6.1) |
| Cardiovascular medication use |  |  |  |
| Lipid-lowering, n (%) | 2,662 (18.9) | 1,288 (16.6) | 1,374 (21.8) |
| Blood pressure-lowering, n (%) | 1,994 (14.2) | 1,035 (13.3) | 959 (15.2) |
| Regular aspirin use, n (%) | 1,442 (10.8) | 632 (8.7) | 810 (13.5) |
| Missing | 762 | 466 | 296 |

Age is at the landmark. Medication use is from PBS records in the six months before the landmark, and diabetes combines self-report at enrolment with PBS and MBS records from the same six months; other characteristics are from enrolment. Incident CAD is over all available follow-up; 434 participants developed CAD within five years (Supplementary Table S2). Percentages exclude missing values. CAD, coronary artery disease; IRSD, Index of Relative Socio-economic Disadvantage; Q1, first quartile; Q3, third quartile; SD, standard deviation; SEIFA, Socio-Economic Indexes for Areas.

### 3.2 Association, added information and prediction performance

No model term showed consistent evidence against proportional hazards (global p-value 0.63 to 0.77 across imputed datasets for both models; Supplementary Figures S3 and S4). The hazard ratio per SD of the PRS was 1.42 (95% CI 1.33–1.52) after adjustment for clinical predictors (Supplementary Table S3). The PRS had the second-largest predictive signal (χ^2^ − df 102.5) after age (167.5), more than five times that of diabetes (18.9), the next strongest clinical predictor after age (**Figure 2**, Supplementary Table S4). The FNI was 19.9% (95% CI 12.8– 27.0) on the variance scale and 18.9% (8.5–28.8) on the likelihood-ratio scale (**Figure 3**). Adding the PRS widened the distribution of predicted risks, and individual changes in risk increased with clinical-model risk and with age (Supplementary Figures S5–S7).

**Figure 2.**
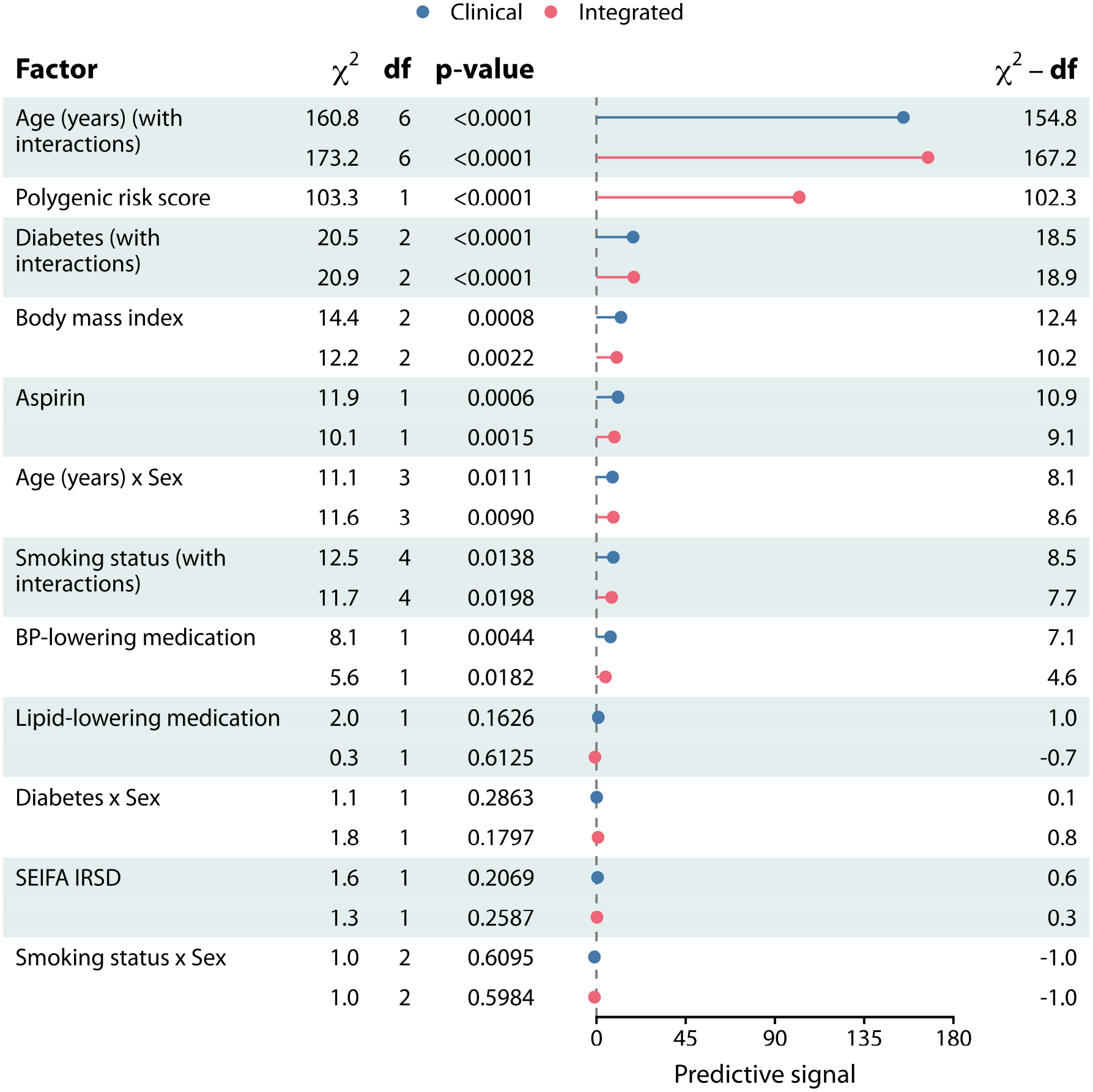
Contribution of each predictor to the clinical and integrated models (n = 14,074; 883 CAD events during follow-up). Likelihood-ratio χ^2^ for all terms involving each predictor, with degrees of freedom (df) and p-values combined across 20 imputed datasets. Points show χ^2^ minus df, which is expected to be 0 for a predictor unrelated to coronary artery disease. Sex has no row because both models are stratified by sex. SEIFA IRSD, Socio-Economic Indexes for Areas Index of Relative Socio-economic Disadvantage.

**Figure 3.**
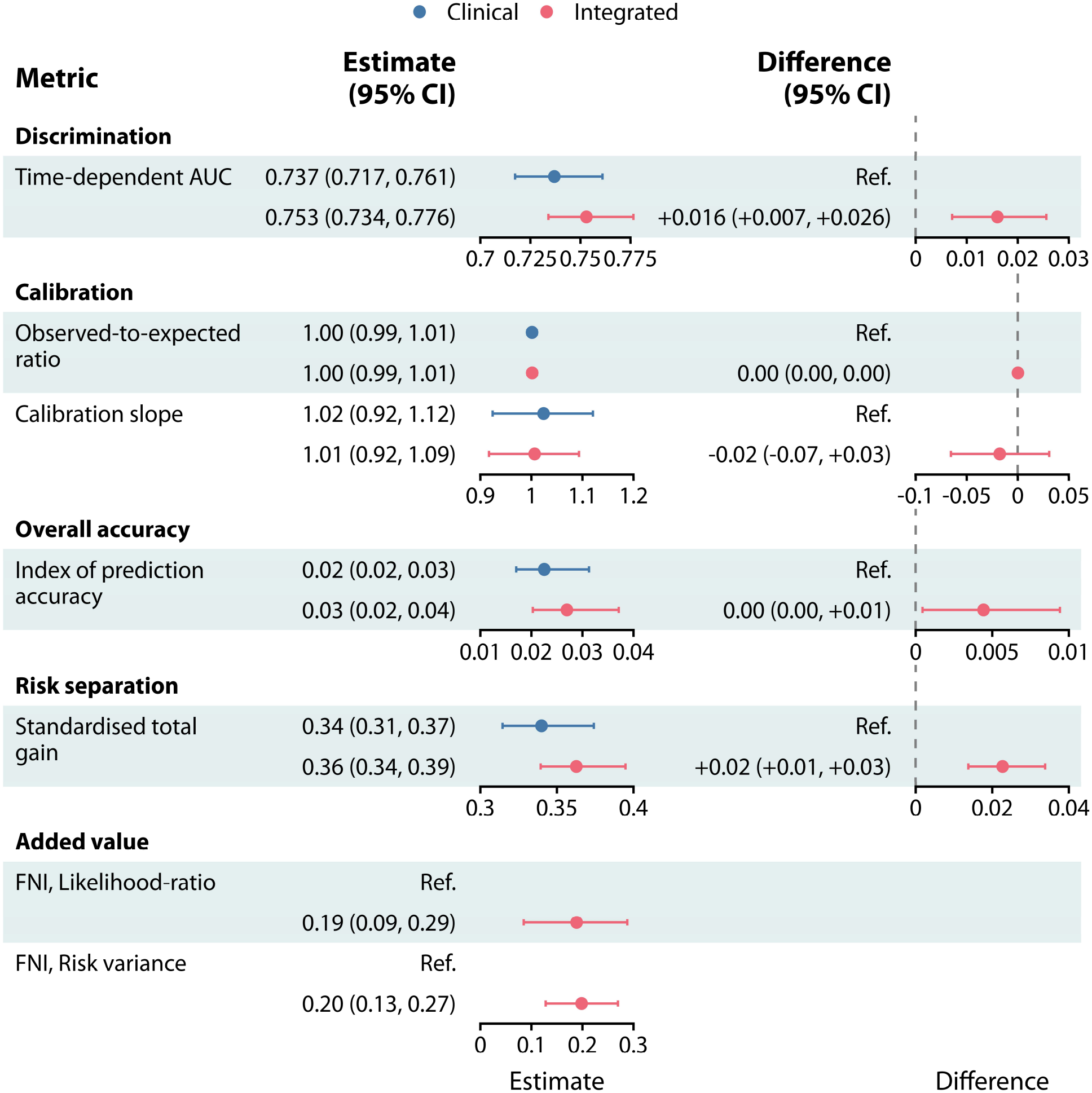
Prediction performance of the clinical and integrated models in the full cohort (n = 14,074; 434 coronary artery disease events within five years). Optimism-corrected five-year estimates (left) and differences, integrated minus clinical (right), with two-stage bootstrap 95% confidence intervals (CI), averaged across 20 imputed datasets (Supplementary Methods S10). The calibration slope is estimated at five years. Differences in the index of prediction accuracy and the standardised total gain are in percentage points. The dashed line marks no difference. AUC, area under the receiver operating characteristic curve.

Adding the PRS modestly improved prediction performance (**Figure 3**, Supplementary Table S5). Time-dependent AUC increased from 0.737 to 0.753 (difference 0.016, 95% CI 0.007–0.026), IPA from 2.25% to 2.70% (0.44 percentage points, 0.05–0.94) and standardised TG from 34.0% to 36.3% (2.3 percentage points, 1.4–3.4). Both models were well calibrated, with O/E ratios of 1.00 (95% CI 0.99–1.01), five-year calibration slopes of 1.02 (0.92–1.12) and 1.01 (0.92–1.09), and ICIs of 0.31 and 0.24 percentage points (**Figure 4**). Around the 10% threshold, the clinical model overpredicted (observed risk about 8% at a predicted 10%), whereas the integrated model agreed closely with observed risk. Above about 13%, both models overpredicted, but observed risk remained above 10%, so treatment decisions were unaffected.

**Figure 4.**
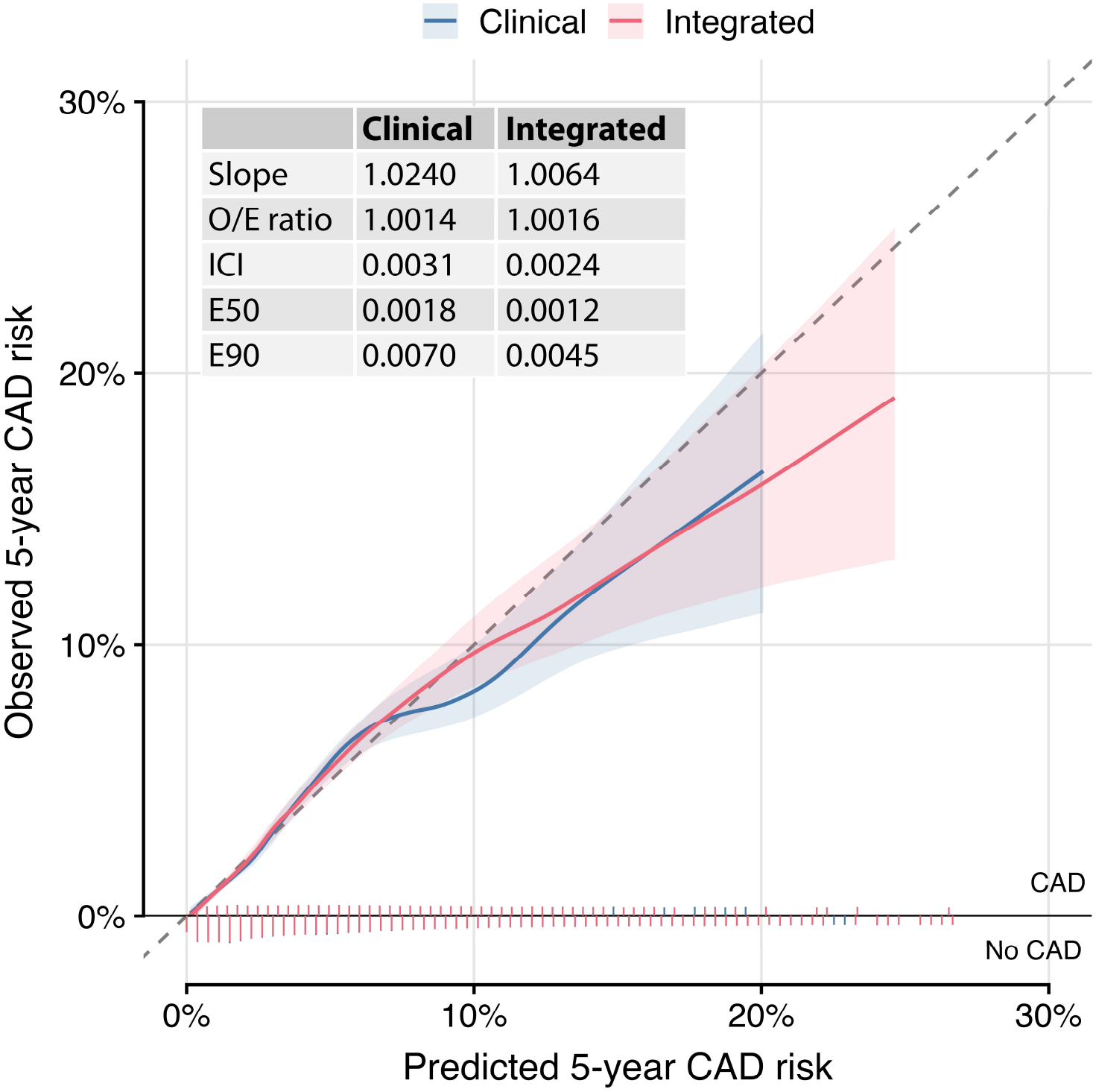
Calibration of the clinical and integrated models in the full cohort (n = 14,074; 434 CAD events within five years). Optimism-corrected LOESScd calibration curves of observed against predicted five-year CAD risk, with pointwise two-stage bootstrap 95% confidence intervals (ribbons), averaged across 20 imputed datasets (Supplementary Methods S7 and S10). The dashed diagonal line marks perfect calibration. Spikes show each model’s predicted risks for participants who developed CAD within five years (above the axis) and for those followed for five years without CAD (below); participants censored before five years are not shown. The inset gives optimism-corrected calibration measures. CAD, coronary artery disease; E50 and E90, median and 90th percentile absolute calibration error; ICI, integrated calibration index; LOESScd, locally estimated scatterplot smoothing for censored data; O/E, observed-to-expected ratio; Slope, calibration slope at five years.

### 3.3 Reclassification and clinical utility

Adding the PRS changed the risk category of 1,634 participants (11.6%). Only 12 participants moved directly between low and high risk, and none of them developed CAD (**Figure 5**). Most movement was among the 2,379 participants at intermediate risk under the clinical model, of whom 28.9% moved to low and 10.7% to high risk. At the 5% threshold, the integrated model placed slightly more CAD cases at or above the threshold than the clinical model (212 [48.8%] versus 209 [48.2%] of the 434) and fewer non-cases (2,384 [17.5%] versus 2,504 [18.4%] of 13,605). At 10%, the integrated model placed more cases at or above the threshold (58 [13.4%] versus 36 [8.3%]) but also more non-cases (430 [3.2%] versus 308 [2.3%]) (Supplementary Tables S6 and S7).

**Figure 5.**
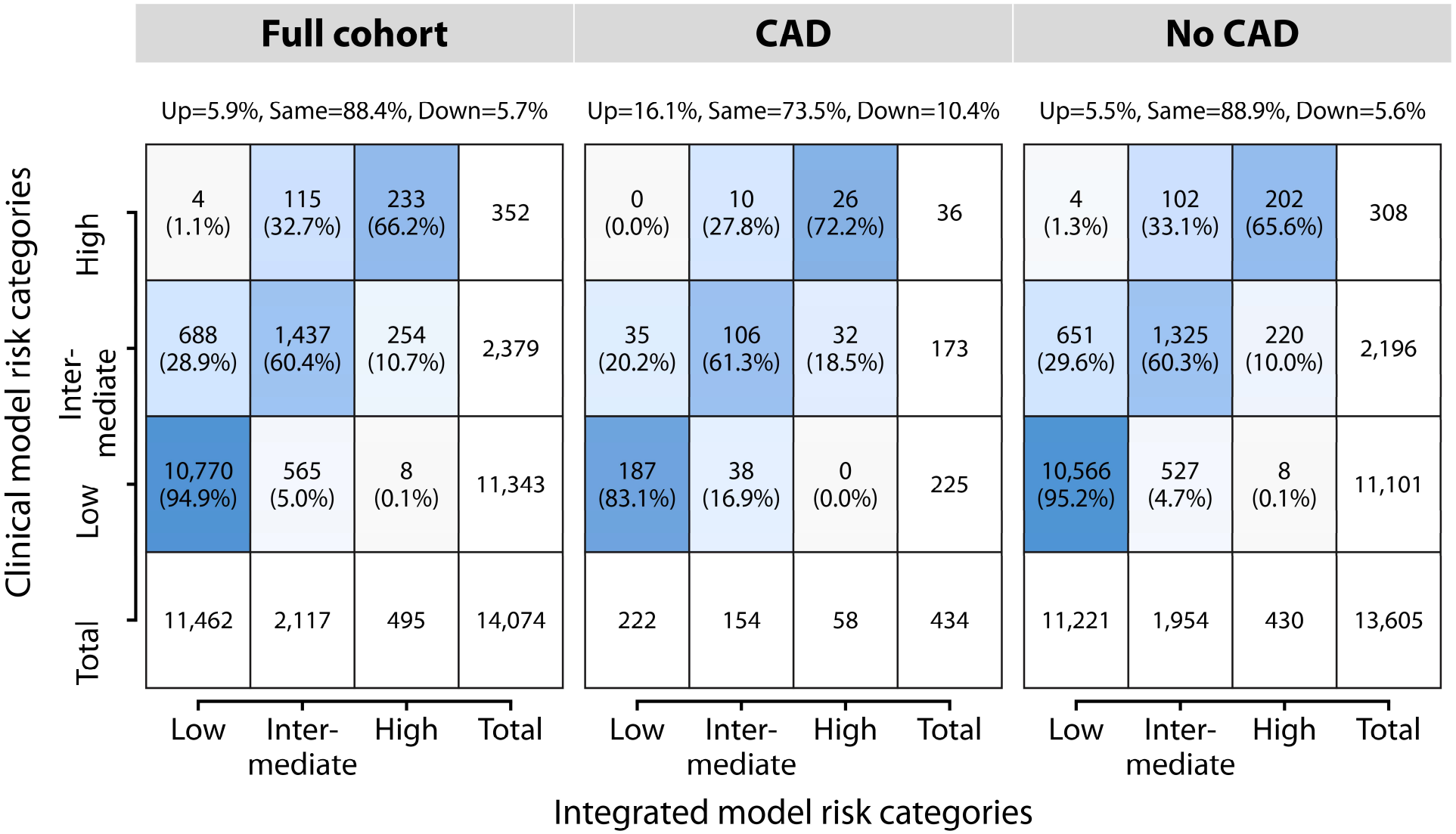
Reclassification. Participants by clinical-model category (rows) and integrated-model category (columns): low (<5%), intermediate (5% to <10%) and high (≥10%) five-year risk, from each participant’s predicted risk averaged across 20 imputed datasets. Panels show the full cohort (n = 14,074, including 35 non-CAD deaths within five years), those who developed CAD within five years (n = 434) and those alive and CAD-free at five years (n = 13,605). Cells give counts with row percentages, margins give category totals, and the line above each panel gives the percentages moving up, staying and moving down. CAD, coronary artery disease.

Five-year CAD incidence was 12.6% (95% CI 9.1–17.4) in participants moved from intermediate to high risk, similar to the 10.2% (7.5–13.9) of those at high risk under the clinical model, and 6.7% (4.9–9.1) in those moved from low to intermediate risk. In those moved from intermediate to low risk, incidence was 5.1% (3.7–7.0), lower than the 7.4% (6.1–8.9) of those who stayed at intermediate risk but more than twice the 2.0% (1.7–2.3) of those at low risk under the clinical model. In the 115 participants moved from high to intermediate risk, incidence was 8.7% (4.8– 15.7) (Supplementary Figure S8).

At the 5% threshold, both models had higher net benefit than treating everyone or no one (50.7 and 56.3 per 10,000). At 10%, the clinical model was slightly worse than treating no one (−1.2) and the integrated model slightly better (4.3). Adding the PRS therefore increased net benefit by 5.5 per 10,000 at both thresholds. About 1,800 people would need a PRS assessment to identify one additional net future case at either threshold, and about 95 and 202 to avoid one net unnecessary treatment at 5% and 10% (**Figure 6**).

**Figure 6.**
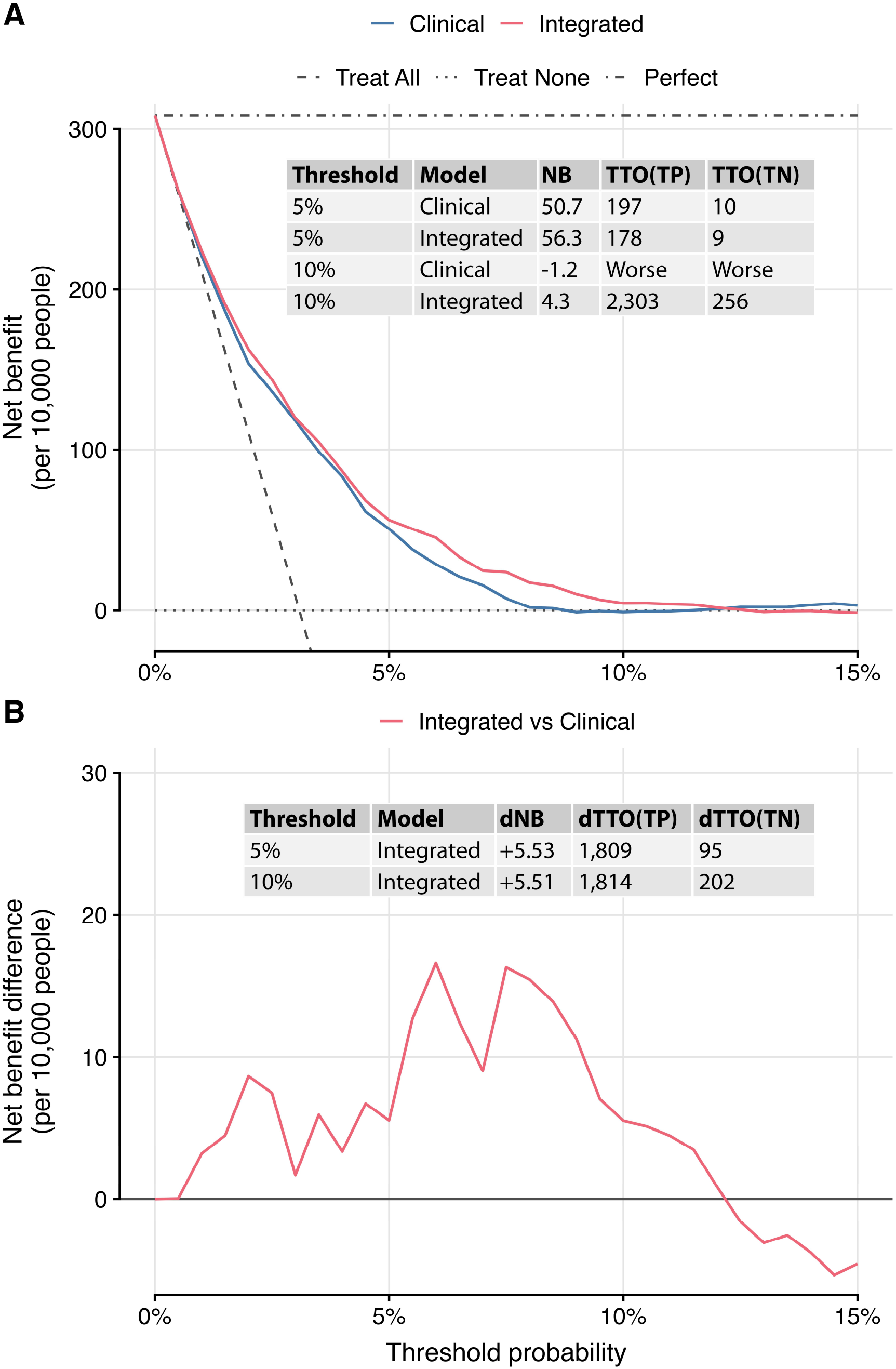
Decision curves for the clinical and integrated models in the full cohort (n = 14,074; 434 CAD events within five years). (A) Optimism-corrected net benefit per 10,000 people, compared with treating everyone, no one, or perfect prediction (the maximum achievable net benefit). (B) Difference in net benefit (dNB), integrated minus clinical. Curves are averaged across 20 imputed datasets. Insets give values at the 5% and 10% thresholds; “Worse” marks a net benefit below that of treating everyone or no one. CAD, coronary artery disease; TTO, test tradeoff, the number of people who must be assessed to gain one net true positive (TP) or net true negative (TN) over the better of treating everyone or no one. dTTO, incremental test tradeoff, the same over the clinical model.

### 3.4 Subgroup results

Subgroup results are in Supplementary Tables S5–S8 and Supplementary Figures S9–S26. The FNI was 22.3% (95% CI 14.1–30.7) in females and 27.4% (17.5–36.9) in males on the variance scale, and 14.2% (1.1–26.2) and 22.9% (7.5–37.9) on the likelihood-ratio scale, with widely overlapping intervals. AUC increased by 0.015 (95% CI −0.003 to 0.033) in females and by 0.025 (0.008 to 0.042) in males, standardised total gain by 3.2 (1.9 to 4.7) and 3.8 (2.4 to 5.3) percentage points, and IPA by 0.52 and 0.41 percentage points, with intervals that included zero.

The clinical model placed 96.3% of females at low risk, and the PRS reclassified 3.5% of females compared with 21.6% of males. In females at 5%, the integrated model placed 4 more future cases but 70 more non-cases at or above the threshold. Five-year CAD incidence was 6.0% (95% CI 3.2–11.4) in females moved from low to intermediate risk and 6.7% (2.9–15.5) in those moved from intermediate to low risk. In males, the PRS increased net benefit by 14.0 per 10,000 at 5% and 4.1 at 10%. In females, the PRS lowered net benefit at 5% (from 13.4 to 12.1 per 10,000) and raised it at 10% (from −4.5 to 2.2 per 10,000), where the clinical model was worse than treating no one.

The FNI was 26.3% (95% CI 17.9–34.2) at 45–59 years and 25.9% (16.3–35.2) at 60–79 years on the variance scale, and 23.7% (3.6–41.7) and 36.9% (12.6–59.7) on the likelihood-ratio scale, with widely overlapping intervals. In the two age groups, AUC increased by 0.020 (95% CI 0.003 to 0.039) and 0.025 (0.009 to 0.042), standardised total gain by 3.1 (1.7 to 4.6) and 3.5 (2.1 to 4.9) percentage points, and IPA by 0.29 and 0.52 percentage points, with intervals that included zero. The clinical model placed 96.1% of participants aged 45–59 years at low risk, and the PRS reclassified only 3.9% of them compared with 21.3% of those aged 60–79 years. At 45–59 years, incidence was 5.0% (2.6–9.5) in those moved from low to intermediate risk and 6.0% (2.8–13.0) in those moved from intermediate to low risk. At 60–79 years, net benefit increased from 104.3 to 119.2 per 10,000 at 5%, and from −0.3 to 13.2 at 10%. At 45–59 years, net benefit at the 5% threshold was lower for the integrated model than for the clinical model (6.2 versus 8.2 per 10,000). At 10%, both models had negative net benefit (clinical −1.9, integrated −2.7 per 10,000) and therefore lacked clinical utility, with 12 participants classified as high risk under the clinical model and 35 under the integrated model, of whom 0 and 2, respectively, developed CAD within five years (Supplementary Table S7).

## 4 Discussion

In this Australian cohort, adding a CAD PRS to clinical predictors modestly improved five-year CAD prediction. The time-dependent AUC increased by 0.016 and IPA by 0.44 percentage points, 11.6% of participants changed risk category, almost always to an adjacent one, and net benefit increased by 5.5 per 10,000 people at both the 5% and 10% thresholds. The PRS added similar information in all subgroups on the variance scale. On the likelihood-ratio scale, estimates were higher in males and at 60–79 years, where the clinical model discriminated less well, but the intervals overlapped widely. Net benefit increased at both thresholds only in males and at 60–79 years.

Our findings are consistent with previous studies. The hazard ratio of 1.42 per SD lies within the range of 1.05 to 1.77 reported in the European Society of Cardiology (ESC) consensus statement^10^ and above those of the two Australian studies (1.24 reported at ages 70 years and older^14^ and 1.32 for CVD^15^). The AUC gain was within the range typically reported for CAD PRSs^10^ and close to the 0.013 of both Australian studies.^14,15^

Adding the PRS moved more future cases up than down, a net upward movement of 5.7% of cases, compared with 6.4% of people with CVD events when a PRS was added to the guideline risk equation in Australian cohorts.^15^ People moved from intermediate to high risk had an incidence similar to that of people the clinical model placed at high risk (12.6% versus 10.2%), whereas those moved from intermediate to low risk had more than twice the incidence of people the clinical model placed at low risk (5.1% versus 2.0%). A UK Biobank study that adjusted SCORE2 risk for a CAD PRS found the same pattern. The PRS moved 9.6% of people at intermediate risk to high risk (compared with 10.7% here), and incidence was 8.1% in those moved to high risk against 9.1% in the original high-risk group, and 2.3% in those moved to low risk against 1.1% in the original low-risk group.^43^ However, whether reclassification improves treatment decisions depends on how each group’s incidence compares with the threshold it crossed, rather than with the incidence of the group it joined.^34^ Incidence was above 5% in people moved from low to intermediate risk, above 10% in those moved from intermediate to high risk and below 10% in those moved from high to intermediate risk, so each of these movements improved treatment decisions on average. In those moved from intermediate to low risk, incidence was close to the 5% threshold, so moving them down made little difference (Supplementary Figure S8). Therefore, the gain in net benefit came mainly from moving people up, in line with recommendations to use a PRS mainly to raise clinical risk estimates rather than to lower them.^43,44^

Predictive performance and reclassification measures do not by themselves show whether using a model improves treatment decisions, which depends on the balance of true and false positives at the treatment threshold.^45^ The small gain in net benefit at both thresholds shows that the PRS improved treatment decisions overall, and at 10% only the integrated model was better than treating no one.

Additional information is most needed at intermediate risk, where the Australian guideline leaves treatment to clinical judgement.^5^ About a quarter of Australians aged 45–74 years in a primary care setting are estimated to be at intermediate risk.^46^ In a previous Australian study, giving a PRS only to people at intermediate CVD risk and treating those moved to high risk increased net benefit at the 10% threshold compared with current practice.^15^ We added the PRS to the risk equation for everyone rather than evaluating targeted testing. Our findings are, nevertheless, consistent with the approach of using the PRS to reclassify people at intermediate clinical risk upwards at the 10% threshold since those moved to high risk had an incidence above 10%. At the 5% threshold, however, the gain came from people moved from low to intermediate risk, whom targeted testing would miss. Whether PRS testing targeted at only people at intermediate risk is cost-effective is unknown. An Australian modelling study found a larger total benefit from giving a PRS to everyone aged 35 years and older and treating those in the top PRS quintile than from giving it only to people at low or moderate clinical risk who attended a Heart Health Check.^47^ Because few eligible adults attend a Heart Health Check, much of this effect is likely due to a greater proportion of the population having had a CVD risk assessment in the first scenario, and the study did not compare PRS-integrated with clinical risk assessment in the same population.

CAD PRSs may be most informative at younger ages, when short-term risk estimated from conventional risk factors is generally low.^10^ A UK primary-care study counted people as high risk when either QRISK2 or QRISK2 with PRS placed them there. This increased the share of future CVD cases identified as high risk more at 40–54 years than at all ages (relative increases of 47.7% and 11.7%), but the nested case-control design could not count the non-cases also flagged.^44^ In our study, the PRS did not increase net benefit at the 5% threshold in people aged 45–59 years or in females. People moved below the threshold had incidences above it, which offset the gain from those moved up. Using the PRS only to move people up, as that study did, would have avoided this loss but gained little, because those moved up across 5% had incidences close to it (Supplementary Figures S21 and S23). Our models assumed the same PRS hazard ratio at all ages, so they would underestimate its value at younger ages if its effect is, in fact, stronger there. Previous Australian studies found larger discrimination gains in males than in females.^14,15^ Our AUC gain was also smaller in females, but the confidence intervals overlapped widely.

### Strengths and limitations

Our study has several strengths. We used a contemporary population-based cohort with linked hospital, mortality and pharmaceutical records, larger and with more events than any single cohort in the two previous Australian studies.^14,15^ We selected the PRS by the size of its discovery GWAS rather than its performance in QSkin, and prespecified both models so that neither was tuned to our data. We imputed missing values rather than excluding participants, and corrected estimates for optimism. Finally, we assessed the PRS across several domains (association, added information, prediction performance, reclassification and clinical utility), whereas most previous studies have reported only reclassification indices and changes in the C-statistic or AUC,^10^ and few have assessed clinical utility.^15,48^

The main limitation of our study is that QSkin did not measure systolic blood pressure or cholesterol, both predictors in the Australian guideline risk equation. We included BMI as a proxy for cholesterol, a standard approach for non-laboratory-based CVD risk equations which have been shown to perform similarly well to laboratory-based equations,^17^ but had no substitute for blood pressure. Our clinical model may therefore perform less well than the guideline equation, leaving more room for the PRS and making our gains larger than would be achieved in practice. This effect may be small, because adding a PRS to the full guideline equation in a pooled analysis of Australian cohorts improved the C-statistic by 0.013,^15^ close to our AUC gain of 0.016. Diabetes prevalence (4.6%) was lower than the 6% reported for Queenslanders aged 45–64 years,^49^ which may reflect a healthier cohort or some under-ascertainment. Unexpectedly, regular aspirin use was associated with higher CAD risk (hazard ratio 1.34, 95% CI 1.12–1.61; Supplementary Table S3), possibly because some users began taking it after an earlier CVD event that we could not detect, as aspirin is poorly captured in PBS records and its indication was not recorded. Questionnaire predictors were available only from enrolment, so changes before the landmark may have been missed, although weight, smoking status and diabetes showed almost perfect agreement when the QSkin survey was repeated after about five months.^50^ The 5% and 10% risk thresholds were developed for overall CVD risk and applied here to CAD, so our analyses show how the models perform at thresholds used in practice, not which thresholds are appropriate for CAD. We tested one CAD PRS in one cohort of European genetic ancestry, with internal validation only, so whether these gains hold for other scores, ancestries and populations is unknown. Few participants were older than 70 years, so our results add little for ages 70–79. The subgroup analyses were exploratory, and observed differences may be due to chance.

## Conclusion

Adding a CAD PRS to a clinical risk model modestly improved five-year CAD prediction and net benefit at the 5% and 10% thresholds. In exploratory analyses, net benefit increased at both thresholds only in males and at ages 60–79 years. Our findings suggest a PRS may be more useful for raising risk estimates than for lowering them. Its value against current guideline-based CVD risk assessment needs testing in trials and cost-effectiveness analyses.

## Data Availability

The de-identified data we analysed are not publicly available. Data from Services Australia cannot be shared; however, other QSkin data may be shared on request to the QSkin Study principal investigator, subject to ethical and regulatory clearances from the host institution. The package and the code that produced all results in the paper and the supplement will be made publicly available at https://github.com/mathew-rm/cpmeval and https://github.com/mathew-rm/cad_prs_added_value_qskin, maintained by the first author. The polygenic risk score weights are available from the PGS Catalog (PGS004697).

https://www.pgscatalog.org/score/PGS004697/

https://github.com/mathew-rm/cad_prs_added_value_qskin

## 5 Acknowledgements

We thank Matthew H. Law and Scott Gordon (QIMR Berghofer) for genotype data processing, including quality control and imputation. MRM used Claude (Anthropic) to check the manuscript draft for clarity and internal consistency, and to review analysis code that MRM wrote. MRM made all changes to the text and the authors take full responsibility for the content.

## 6 Sources of Funding

MRM is supported by a QIMR Berghofer Cardiovascular Disease Prevention PhD Scholarship and The University of Queensland Research Training Scholarship. DCW and SM are supported by National Health and Medical Research Council of Australia Investigator Grants (APP2026567 and APP2034568, respectively). EP is supported by a Future Leader Fellowship from the National Heart Foundation of Australia (107210). The QSkin Study is supported by National Health and Medical Research Council of Australia Clinical Trials and Cohort Studies Grants (GNT1185416, GNT2054333). The funders had no role in study design, analysis, interpretation, writing or the decision to submit.

## 7 Disclosures

Dr MacGregor is a paid consultant for and holds stock in Seonix Bio Ltd, a company that develops polygenic risk scores for eye disease, and holds a granted patent on methods for assessing glaucoma risk. Dr Seviiri holds stock options in Seonix Bio Ltd. Dr Shah is a member of the editorial board of Circulation: Genomic and Precision Medicine. The other authors report no conflicts.

## 8 Supplemental Material

Supplemental Methods

Figures S1–S26

Tables S1–S8

TRIPOD+AI Checklist

Supplementary References

## Non-standard Abbreviations and Acronyms

AUC: area under the receiver operating characteristic curve CAD coronary artery disease
CVD: cardiovascular disease
E50: median absolute difference between predicted risk and the optimism-corrected calibration curve
E90: 90th percentile of the absolute difference between predicted risk and the optimism-corrected calibration curve
ESC: European Society of Cardiology
FNI: fraction of new information
GWAS: genome-wide association study
ICD-10-AM: International Statistical Classification of Diseases and Related Health Problems, Tenth Revision, Australian Modification
ICI: integrated calibration index
IPA: index of prediction accuracy
IRSD: Index of Relative Socio-economic Disadvantage
LOESScd: locally estimated scatterplot smoothing for censored data
MBS: Medicare Benefits Schedule
NDI: National Death Index
O/E: observed-to-expected (ratio)
PBS: Pharmaceutical Benefits Scheme
PGS: Polygenic Score (as in PGS Catalog)
PRS: polygenic risk score
QHAPDC: Queensland Hospital Admitted Patient Data Collection
SEIFA: Socio-Economic Indexes for Areas
TG: total gain
TRIPOD: Transparent Reporting of a multivariable prediction model for Individual Prognosis Or Diagnosis

## Notes

### Competing Interest Statement

The authors have declared no competing interest.

### Author Declarations

QIMR Berghofer Human Research Ethics Committee, Brisbane, Australia (approval numbers P3956, P1309 and P2034). All participants gave written informed consent.

